# Adjunctive Melatonin in Methamphetamine-Induced Psychosis: Clinical Improvement and Associated Metabolic Changes in a Randomized Controlled Trial

**DOI:** 10.64898/2026.12.29.26371575

**Authors:** Anh Ngoc Tran, Abbas F. Abbas, Patraporn Kinorn, Warangkana Rukngan, Rossarin Tansawat, Pannipa Janta, Nureesun Mahamad, Michael Maes, Rasmon Kalayasiri

## Abstract

**Introduction:** Methamphetamine-induced psychosis (MAP) involves neurotransmitter dysregulation, immune disturbances and oxidative stress. Melatonin, an immune regulator and antioxidant, has shown protective effects against methamphetamine toxicity in preclinical studies. This trial examined the effect of adjunctive melatonin on psychotic symptoms and the associations between clinical improvement and plasma metabolic changes.

**Methods:** In this double-blind, randomized, placebo-controlled trial, 64 male inpatients with DSM-5-TR MAP received melatonin 10 mg or placebo nightly for 28 days in addition to standard treatment with risperidone. Psychotic symptoms were assessed with the Positive and Negative Syndrome Scale (PANSS) and the Paranoia Worries Questionnaire (PWQ) on Days 1, 4, 7, 10, 14, 21 and 28, and plasma metabolites were measured on Days 1 and 28. Treatment effects on PANSS scores were analyzed with generalized estimating equations adjusted for baseline scores and risperidone dose (intention-to-treat), with false discovery rate (FDR) correction. Time to sustained resolution of severe paranoia was analyzed with Kaplan–Meier and Cox models adjusted for baseline PWQ score and risperidone dose. Changes from Day 1 to Day 28 in plasma metabolites selected by machine-learning models were examined within the melatonin group with generalized estimating equations adjusted for risperidone dose. Associations between changes in symptoms and metabolites were examined with Spearman correlation and linear regression. This trial was registered with number TCTR20240529005.

**Results:** At Day 28, the melatonin group had lower scores than the placebo group on the PANSS total (-10.7 points, 95% CI -19.9 to -1.4), positive (-3.3, -5.3 to -1.2) and negative (-2.6, -4.7 to -0.4) scales; all differences remained significant after FDR correction (q ≤ 0.024). Sustained resolution of severe paranoia occurred earlier with melatonin (hazard ratio 1.99, 95% CI 1.03–3.84). In the melatonin group, serotonin, xanthosine and 3,4-dihydroxymandelic acid decreased and lysophosphatidylcholine (12:0), lysophosphatidylethanolamine (0:0/18:3), deoxycholic acid glycine conjugate (DCA-glycine) and epi-inositol increased from Day 1 to Day 28 after adjustment for risperidone dose (all q ≤ 0.012). In the melatonin group, improvement in positive symptoms was nominally associated with changes in xanthosine, lysophospholipids and DCA-glycine, but none of these associations remained significant after FDR correction. No metabolite was associated with the change in negative symptoms.

**Conclusion:** Adjunctive melatonin 10 mg improved psychotic symptoms and accelerated the resolution of severe paranoia in patients with MAP. Melatonin treatment was accompanied by changes in serotonin, purine, lysophospholipid and bile acid metabolites, which may partly reflect recovery during treatment. Larger trials including women are needed to confirm these findings.

## 1. INTRODUCTION

Methamphetamine (MA) is a popular illicit stimulant worldwide (United Nations Office on Drugs and Crime, 2025). In Thailand, although cannabis is more popular, MA is considered the most problematic illegal substance (Kalayasiri, 2016; United Nations Office on Drugs and Crime, 2026) due to its harmful psychiatric adverse effects. Methamphetamine-induced psychosis (MAP) develops in about a third of people using MA (Lecomte et al., 2018; Tran & Kalayasiri, 2025). The disorder is characterized by typical psychotic symptoms such as delusions, hallucinations, disturbances in thought processes, agitation, and violent behaviors (Chiang et al., 2019; Stacy et al., 2024). Current treatment for MAP mainly focuses on antipsychotics, targeting dopamine and other neurotransmitter activity (Fluyau et al., 2019; Glasner-Edwards & Mooney, 2014; Srisurapanont et al., 2021; Verachai et al., 2014; G. Wang et al., 2016). However, a substantial number of patients progress to chronic psychosis, despite long-term MA cessation (Akiyama et al., 2011; Chiang et al., 2019; Kittirattanapaiboon et al., 2010; Voce et al., 2019).

Several studies demonstrated the similarity between MAP and schizophrenia (SCZ), a chronic psychotic condition. Besides the same symptom profiles, MAP and SCZ are related to increased neuroinflammation as well as elevated oxidative stress (Al-Hakeim et al., 2022, 2023; Kalayasiri et al., 2023; Maes et al., 2021, 2024). Recently, metabolomic investigations revealed that exposure to MA can lead to metabolic alterations, including disruption of lipid homeostasis, dysregulation of amino acid pathways, elevation of oxidative markers, and reduction of antioxidant defense (Chang et al., 2007; Cheng et al., 2023; Herland et al., 2020; Mamat et al., 2026; X. Wang et al., 2024). Similar metabolomic alterations have also been identified in patients with SCZ or other psychotic disorders (Al-Suleh et al., 2025; Crocker et al., 2014; Fraguas et al., 2019; Jaskiw et al., 2025; Kawaguchi et al., 2026; Kouidrat et al., 2015). Furthermore, these changes are associated with the severity of psychosis as well as cognitive functions (Kawaguchi et al., 2026), while specific metabolic signatures are linked to the antipsychotic treatment response in patients with psychotic disorders (King et al., 2026).

As mentioned above, the present management of MAP primarily targets the neurotransmitter dysregulation aspect of the condition, while therapies that focus on immune disturbances, oxidative stress, and metabolic alterations remain limited. Among potential interventions studied, melatonin has demonstrated strong neuroprotective properties against MA-induced neurotoxicity. Pre-clinical research indicates that melatonin could attenuate MA-induced inflammatory responses, enhance antioxidant defense, and reduce oxidative damages (Ali et al., 1999; Jumnongprakhon et al., 2015, 2016b, 2016a, 2017; Lwin et al., 2021). Additionally, melatonin has been shown to restore metabolic profiles (Amaral et al., 2019; Bonnefont-Rousselot, n.d.; Jenwitheesuk et al., 2014). However, while the efficacy of melatonin in mitigating MA toxicity is well-documented in animal models, the clinical evidence in human population, especially in patients with MAP, is scarce. Therefore, the present study aims to investigate the effect of melatonin in patients with MAP. We hypothesize that melatonin improves psychotic symptoms and is associated with changes in metabolic pathways potentially relevant to MAP.

## 2. METHODS

### 2.1. Study design and setting

The present study was a double-blind, randomized, placebo-controlled trial. The study took place at the Princess Mother National Institute on Drug Abuse Treatment located in Pathum Thani Province, Thailand. Participants were recruited from four inpatient wards, which focus on treating individuals with stimulant-related problems.

### 2.2. Participants

We recruited participants aged 18 years or older, who were diagnosed with MAP, according to the Diagnostic and Statistical Manual of Mental Disorders, Fifth Edition, Text Revision (DSM-5-TR) criteria and admitted to the institute. We excluded participants with a history of any primary psychiatric disorders, transplant surgery, auto-immune diseases, inflammatory conditions, allergic diseases, orchronic illnesses. Participants were also excluded if they reported using any other substances within one month prior to admission, with the exception of alcohol, nicotine, and MA. Participants were withdrawn from the trial if they developed severe adverse events, were discharged prior to 28 days, or failed to complete two blood sample collections for biomarker assays.

### 2.3. Randomization, allocation concealment, and blinding

Upon admission to the institute, candidate participants were screened for eligibility. Because participants were admitted with acute psychotic symptoms, written informed consent was obtained from their representatives (spouse, parent, descendant, guardian or another person responsible for the participant’s care), in accordance with the Mental Health Act of Thailand (2008). Representatives were invited to a private consultation room, where the purpose of the trial, its potential risks and benefits and the right to withdraw at any time were explained by a research assistant, and they could discuss the decision with the treating clinicians before signing the consent form.

After written informed consent had been obtained, participants were randomly assigned in a 1:1 ratio to receive either adjunctive melatonin or placebo. The allocation sequence was generated by the study statistician in Stata version 18.0 using permuted blocks of randomly varying sizes (2, 4 and 6). The printed sequence was sealed in an envelope and given to the study pharmacist, who was not involved in recruitment or outcome assessment and who packed the study medication into 64 identical boxes labeled only with the study identification number. Melatonin and placebo tablets were identical in appearance. Participants, their representatives, treating clinicians, investigators and outcome assessors remained unaware of the allocation throughout the study.

### 2.4. Interventions and treatment regimens

All participants in both groups received the standard treatment of the hospital for MAP (treatment as usual), which included an antipsychotic (risperidone, 1–4 mg per day), vitamin B and vitamin C.

Intravenous diazepam and/or haloperidol were allowed to control aggressive or violent behavior; however, none of the participants received these rescue medications during the study period. Trihexyphenidyl, beta-blockers and benzodiazepines were allowed for antipsychotic side effects such as extrapyramidal symptoms and akathisia. For adjunctive treatment to the hospital standard treatment for MAP, patients in the experimental group received 10 mg of prolonged-release melatonin, while those in the control group received an identical placebo. The intervention period for all participants was 28 days.

### 2.5. Blood sample collection

Blood samples were collected on Day 1 (pre-treatment) and Day 28 (post-treatment). On each collection day, 6 mL of fasting venous blood was drawn at 8 a.m. into ethylenediaminetetraacetic acid (EDTA, purple-top) tubes. Samples were kept at 4 °C and transported immediately in insulated containers with cool packs to the Center of Excellence in Immunology and Immune-Mediated Diseases, Faculty of Medicine, Chulalongkorn University. Plasma was separated within 3–4 hours of blood collection, aliquoted and stored at -80 °C. Plasma samples were subsequently transferred to the Faculty of Pharmaceutical Sciences for liquid chromatography–quadrupole time-of-flight (LC-QTOF) metabolomic analysis at the Halal Research Center, Chulalongkorn University. All samples were processed using the same procedure at both time points and in both trial arms.

### 2.6. Sample processing

Plasma samples were prepared using protein precipitation and liquid-liquid extraction approach. A 200 µL aliquot of each plasma sample was transferred into a 2 mL Eppendorf tube, to which 800 µL of a cold extraction solvent was added. The extraction solvent was prepared as a 1:1 (v/v) mixture of methanol and ethanol, spiked with cholic acid as an internal standard at a concentration of 1.25 µg/mL. Following the addition of solvent, samples were vortexed for 30 seconds and then sonicated for 20 minutes at room temperature to ensure thorough protein denaturation and metabolite extraction. Samples were subsequently centrifuged at 14,000 rpm at 0°C for 20 minutes to pellet precipitated proteins, and the resulting supernatant was carefully collected into a fresh Eppendorf tube.

The collected supernatant was evaporated to dryness using a speed vacuum centrifuge (SCANVAC, Labogene ApS, Lynge, Denmark) operating at 2,000 rpm and 45°C for approximately 4–5 hours. The dried residue was then reconstituted in 200 µL of a reconstitution solvent consisting of methanol and deionized water at a ratio of 4:1 (v/v). Reconstituted samples were again vortexed for 30 seconds and sonicated for 20 minutes at room temperature. A final centrifugation step at 14,000 rpm, 0°C, for 20 minutes was performed, and the resulting supernatant was filtered through a 0.22 µm polytetrafluoroethylene (PTFE) syringe filter before being transferred into 2 mL high-performance liquid chromatography (HPLC) vials for analysis.

### 2.7. Outcome measurements

#### 2.7.1. Psychosis measurements

The Thai version of the Positive and Negative Syndrome Scale (PANSS) was used to assess the severity of and improvement in psychotic symptoms (Nilchaikovit et al., 2000). The scale comprises 33 items rated from 1 (absent) to 7 (extreme) and is divided into four subscales: positive symptoms (7 items), negative symptoms (7 items), general psychopathology (16 items), and agitation risk (3 items) (Nilchaikovit et al., 2000).

In addition, participants completed the self-report Paranoia Worries Questionnaire (PWQ), which consists of five questions rated from 0 to 4 according to the participant’s experiences (Freeman et al., 2020). A total PWQ score of 5 or above indicated severe paranoia worry (Freeman et al., 2020), and participants were classified as having resolved severe paranoia when their PWQ score fell below 5 and remained below 5 until the end of follow-up.

#### 2.7.2. Adverse events

Extrapyramidal symptoms were assessed daily by trained research nurses with the modified Thai Simpson–Angus Scale, and adverse events of melatonin were recorded daily with a structured adverse event form designed by the investigators based on the information provided by the manufacturer.

#### 2.7.3. Metabolites measurement

Chromatographic separation was performed on a Dionex Ultimate 3000 ultra-high-performance liquid chromatography (UHPLC) system (Thermo Fisher Scientific, Waltham, MA, USA) coupled to a QTOF impact II mass spectrometer (Bruker Daltonics, Bremen, Germany). Metabolites were separated on an Acclaim 120 C18 reverse-phase column (100 mm × 2.1 mm, 3 µm particle size; Thermo Scientific, Sunnyvale, CA, USA). The mobile phase consisted of two components: 0.1% formic acid in water (phase A) and 0.1% formic acid in acetonitrile (phase B). A gradient elution program was applied, beginning at 99% A/1% B at 0 minutes, transitioning to 1% A/99% B by 15 minutes, holding until 20 minutes, and then returning to initial conditions at 20.1 minutes for a 5-minute re-equilibration period. The flow rate was maintained at 0.3 ml/min, with an injection volume of 1 µL per sample. Mass spectra were acquired over a range of m/z 50–1200, with collision energies set at 20.0 eV and 10.0 eV for positive and negative ionization modes, respectively.

Raw data acquired by LC-QTOF mass spectrometry were processed using MS-DIAL software, which enabled peak detection, alignment, and deconvolution of mass spectral features. Metabolite annotation was carried out by matching acquired tandem mass spectrometry (MS/MS) spectra against multiple spectral databases, including the MS-DIAL built-in library, the National Institute of Standards and Technology (NIST) database, and the Human Metabolome Database (HMDB). Following annotation and data cleaning, the resulting dataset was used for statistical analysis.

### 2.8. Statistical analysis

#### 2.8.1. Descriptive analysis

Participant characteristics at baseline were reported by randomized group and overall. Continuous variables were reported as mean (standard deviation [SD]) or median (interquartile range [IQR]) as appropriate. Categorical characteristics were reported as frequency (%). Consistent with the CONSORT 2025 recommendations (Hopewell et al., 2025), baseline characteristics were compared descriptively between randomized treatment groups without formal significance testing. The magnitude and potential prognostic relevance of baseline imbalances were considered.

#### 2.8.2. Analysis studied samples

The primary analyses followed the intention-to-treat (ITT) principle and included all 64 randomized participants in the groups to which they were allocated, using all available data. Per-protocol (PP) analyses, which excluded the two participants who discontinued the study before Day 28 (n = 62), were performed as supportive analyses. Of these two participants, one (melatonin group) discontinued immediately after Day 1 and, having no post-baseline assessment, did not contribute to the baseline-adjusted clinical models. Neither participant provided a Day 28 blood sample; because metabolomic changes were analyzed within the melatonin group only, the metabolomic analyses included 31 participants.

#### 2.8.3. Clinical improvement analysis

Changes in clinical outcomes over time were analyzed using generalized estimating equations (GEE) with a Gaussian distribution, an identity link, an exchangeable working correlation structure, and robust (sandwich) standard errors (Liang & Zeger, 1986). The primary clinical outcomes were PANSS total, positive and negative subscale scores, which were assessed at seven visits (Days 1, 4, 7, 10, 14, 21, and 28). For each outcome, post-baseline scores were the dependent variable, and the models included the baseline (Day 1) score, the risperidone dose, treatment, ln(Day), and the treatment × ln(Day) interaction. Time was modeled as the natural logarithm of the study day to account for the larger symptom improvement during the first days of treatment and the slower improvement thereafter. Risperidone dose (mg/day) was recorded on Day 1 and Day 28 and was entered as a time-varying covariate (Day 1 dose for Days 4 to 21 and Day 28 dose for Day 28); the missing Day 1 dose of one participant was replaced by the mean (White & Thompson, 2005). The treatment × ln(Day) coefficient estimated the between-group difference in the rate of change (melatonin vs placebo), tested with a Wald χ^2^ test, and the baseline-adjusted between-group difference at Day 28 was estimated as the treatment coefficient plus ln(28) × the interaction coefficient, with its 95% confidence interval. Between-group differences on each assessment day (Figure 2) were estimated in the same way, with ln(Day) in place of ln(28). Within-group changes from Day 1 to Day 28 were estimated with GEE fitted separately in each group, with time (Day 28 vs Day 1) as the predictor and the time-varying risperidone dose as a covariate. Benjamini–Hochberg false discovery rate (FDR)-adjusted q-values were calculated across the three primary clinical outcomes, separately for the treatment × ln(Day) interactions, the Day 28 differences and the within-group changes in each group (Benjamini & Hochberg, 1995).

Time-to-event analysis was employed to analyze sustained resolution of severe paranoia worry. Sustained resolution of severe paranoia worry was defined as a PWQ score below 5 that remained below 5 at all subsequent assessments until Day 28. This analysis was restricted to participants with severe paranoia worry at baseline. The time to the event was the first assessment at which the criterion was met. Participants who did not experience the event by Day 28 or who withdrew were censored at their last available assessment. Kaplan–Meier curves were plotted by treatment group and compared using the log-rank test. A Cox proportional hazards model (Breslow method for ties) was fitted with adjustment for the baseline score and risperidone dose; as in the GEE models, the risperidone dose was entered as a time-varying covariate. Results were reported as hazard ratios (HRs) with 95% confidence intervals (CIs), and the proportional hazards assumption was assessed using Schoenfeld residuals.

#### 2.8.4. Associations between metabolites and clinical improvement

##### 2.8.4.1. Metabolites selection

Candidate metabolites were identified by comparing pre- and post-treatment samples within the melatonin group using seven machine-learning classification models, including elastic net, partial least squares discriminant analysis (PLS-DA), orthogonal PLS-DA (OPLS-DA), sparse PLS-DA, and random forest. Multilevel versions of the models with within-subject centering were used to account for the paired design. Model performance was evaluated with repeated 5-fold cross-validation (5,000 repeats, with folds grouped by participant), nested cross-validation (5 inner and 5 outer folds, 10 repeats), and permutation testing (500 permutations, permuting within participants). The area under the receiver operating characteristic curve (AUC) and accuracy were used for all models, and R²Y (explained variation in class membership) and Q² (cross-validated predictive ability) for the PLS-based models. Metabolites were retained when they showed a significant FDR-adjusted Wilcoxon signed-rank test (FDR < 0.05; |rank-biserial r| ≥ 0.30) and were supported by at least one of the seven models. Of 166 annotated metabolites, 12 met these criteria and two of them were excluded because they are exogenous compounds.

##### 2.8.4.2. Metabolite changes within melatonin group

The selected metabolites were log10-transformed and then standardized to z-scores using the mean and standard deviation of the melatonin group at baseline (Day 1). Based on the HMDB and literature, three functional metabolic modules were defined (module 1: dopamine and 3,4-dihydroxymandelic acid [3,4-DHMA]; module 2: dopamine and serotonin; module 3: lysophosphatidylcholine [LPC] 12:0 and lysophosphatidylethanolamine [LysoPE] 0:0/18:3), and each module score was calculated as the sum of the z-scores of its component metabolites.

Changes from Day 1 to Day 28 in the selected metabolites and modules were examined within the melatonin group with GEE (Gaussian distribution, identity link, exchangeable working correlation, robust standard errors), with time (Day 28 vs Day 1) as the predictor and the risperidone dose (mg/day on Day 1 and Day 28) as a time-varying covariate; models for the modules were additionally adjusted for body mass index. The paired values were also compared with the Wilcoxon signed-rank test, the test used for metabolite selection, which is less sensitive than the mean change to a few large changes. p-values of both tests were adjusted with the Benjamini–Hochberg FDR procedure across the 13 metabolites and modules. Because the metabolites were selected on the basis of their pre–post change in the melatonin group, these within-group tests are descriptive.

##### 2.8.4.3. Associations between clinical improvements and metabolite changes

The associations between changes in positive and negative psychotic symptoms (PANSS positive and negative subscale scores) and changes in metabolites and modules were examined in the melatonin group using Spearman’s rank correlation and linear regression. Changes were calculated as Day 28 minus Day 1 values. As a sensitivity analysis, the linear regression models were additionally adjusted for the change in risperidone dose. Because these analyses were exploratory, unadjusted p-values are reported together with FDR-adjusted q-values across the 13 metabolites and modules for each subscale.

##### 2.8.4.4. Adverse events

The proportions of participants with extrapyramidal symptoms and adverse events were compared between groups with Fisher’s exact test.

All tests were two-sided, and p < 0.05 was considered statistically significant. In the Results, Δ denotes the baseline-adjusted between-group difference at Day 28 (melatonin - placebo), within-group changes are changes from Day 1 to Day 28 (Day 28 - Day 1), and values in square brackets are 95% confidence intervals.

### 2.9. Ethical considerations and trial registration

This trial was approved by Institutional Review Board of Chulalongkorn University, number 0731/67 and Ethics Committee of the Princess Mother National Institute of Drug Abuse Treatment, number 020/2025. The trial was also registered in the Thai Clinical Trials Registry; the registration number is TCTR20240529005.

## 3. RESULTS

### 3.1. Participants

From July 2025 to December 2025, 96 patients were assessed for eligibility, of whom 32 did not meet the eligibility criteria. The remaining 64 participants were randomly allocated to the melatonin or placebo group (32 per group). One participant in each group discontinued the study before Day 28 because of early discharge (one after Day 1 and one after Day 10). All 64 randomized participants were included in the ITT analysis, and the 62 participants who completed the study (31 per group) were included in the PP analysis. The CONSORT flow diagram is shown in Figure 1.

**Figure 1.**
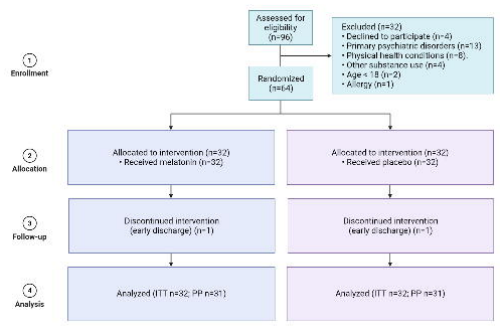
CONSORT flow diagram of the trial. Note. Of 96 patients assessed for eligibility, 32 were excluded and 64 were randomized (32 per group). One participant in each group discontinued before Day 28 because of early discharge (one after Day 1 and one after Day 10). ITT: n = 64; PP: n = 62. ITT = intention-to-treat; PP = per-protocol.

### 3.2. Baseline characteristics

Although eligibility was not restricted by sex, only male patients were admitted during the recruitment period, and almost all participants used methamphetamine by smoke inhalation. Compared with the placebo group, the melatonin group had a lower proportion of participants who were employed and a higher mean MA dose (Table 1), as well as higher mean baseline PANSS total, positive and negative scores (Table 2) and PWQ scores (8.5 ± 4.8 vs 7.4 ± 5.8). Risperidone doses were similar in the two groups on Day 1 (experimental group 2.68 ± 1.22 mg/day; control group 2.50 ± 1.14 mg/day) and Day 28 (2.16 ± 1.24 vs 2.32 ± 1.22 mg/day), and no participant received rescue intravenous diazepam or haloperidol. Baseline characteristics of the ITT and PP populations are presented in Table 1.

**Table 1.** Baseline characteristics of the intention-to-treat and per-protocol populations.

| **Characteristic** | **ITT placebo (n = 32)** | **ITT melatonin (n = 32)** | **ITT overall (n = 64)** | **PP placebo (n = 31)** | **PP melatonin (n = 31)** | **PP overall (n = 62)** |
|---|---|---|---|---|---|---|
| ***Socio-demographics*** |  |  |  |  |  |  |
| Male, n (%) | 32 (100.00) | 32 (100.00) | 64 (100.00) | 31 (100.00) | 31 (100.00) | 62 (100.00) |
| Age, years, mean (SD) | 36.28 (8.88) | 33.31 (6.88) | 34.80 (8.02) | 35.87 (8.71) | 33.35 (6.99) | 34.61 (7.93) |
| BMI, kg/m<sup>2</sup>, mean (SD) | 22.19 (3.93) | 22.74 (4.24) | 22.46 (4.06) | 22.25 (3.98) | 22.74 (4.24) | 22.49 (4.09) |
| Education: Primary, n (%) | 14 (43.75) | 8 (25.00) | 22 (34.38) | 14 (45.16) | 8 (25.81) | 22 (35.48) |
| Education: Lower-secondary, n (%) | 10 (31.25) | 14 (43.75) | 24 (37.50) | 9 (29.03) | 14 (45.16) | 23 (37.10) |
| Education: Upper-secondary, n (%) | 7 (21.88) | 6 (18.75) | 13 (20.31) | 7 (22.58) | 5 (16.13) | 12 (19.35) |
| Education: Higher education, n (%) | 1 (3.12) | 4 (12.50) | 5 (7.81) | 1 (3.23) | 4 (12.90) | 5 (8.06) |
| Employed, n (%) | 15 (46.88) | 7 (21.88) | 22 (34.38) | 14 (45.16) | 6 (19.35) | 20 (32.26) |
| Place of living: Bangkok, n (%) | 9 (28.12) | 9 (28.12) | 18 (28.12) | 8 (25.81) | 8 (25.81) | 16 (25.81) |
| Place of living: Other, n (%) | 23 (71.88) | 23 (71.88) | 46 (71.88) | 23 (74.19) | 23 (74.19) | 46 (74.19) |
| ***Substance use history*** |  |  |  |  |  |  |
| Tobacco, n (%) | 24 (75.00) | 26 (81.25) | 50 (78.12) | 24 (77.42) | 25 (80.65) | 49 (79.03) |
| Alcohol, n (%) | 16 (50.00) | 12 (37.50) | 28 (43.75) | 16 (51.61) | 11 (35.48) | 27 (43.55) |
| Opioid, n (%) | 30 (93.75) | 29 (90.62) | 59 (92.19) | 29 (93.55) | 28 (90.32) | 57 (91.94) |
| Cannabis, n (%) | 1 (3.12) | 6 (18.75) | 7 (10.94) | 1 (3.23) | 6 (19.35) | 7 (11.29) |
| Kratom, n (%) | 4 (12.50) | 1 (3.12) | 5 (7.81) | 4 (12.90) | 1 (3.23) | 5 (8.06) |
| Other□, n (%) | 0 (0.00) | 1 (3.12) | 1 (1.56) | 0 (0.00) | 1 (3.23) | 1 (1.61) |
| ***Methamphetamine use patterns*** |  |  |  |  |  |  |
| Route: Injection, n (%) | 0 (0.00) | 1 (3.12) | 1 (1.56) | 0 (0.00) | 1 (3.23) | 1 (1.61) |
| Route: Inhalation, n (%) | 31 (96.88) | 31 (96.88) | 62 (96.88) | 30 (96.77) | 30 (96.77) | 60 (96.77) |
| Route: Oral, n (%) | 1 (3.12) | 0 (0.00) | 1 (1.56) | 0 (0.00) | 0 (0.00) | 0 (0.00) |
| Route: Other, n (%) | 1 (3.12) | 1 (3.12) | 2 (3.12) | 1 (3.23) | 1 (3.23) | 2 (3.23) |
| Heaviest frequency: <1 time/week, n (%) | 6 (18.75) | 6 (18.75) | 12 (18.75) | 6 (19.35) | 6 (19.35) | 12 (19.35) |
| Heaviest frequency: 1–2 time(s)/week, n (%) | 8 (25.00) | 3 (9.38) | 11 (17.19) | 7 (22.58) | 3 (9.68) | 10 (16.13) |
| Heaviest frequency: 3–4 times/week, n (%) | 18 (56.25) | 23 (71.88) | 41 (64.06) | 18 (58.06) | 22 (70.97) | 40 (64.52) |
| Dose, pills/time, mean (SD) | 3.50 (3.56) | 5.69 (7.33) | 4.59 (5.82) | 3.55 (3.60) | 5.84 (7.40) | 4.69 (5.89) |
| Age at onset, years, mean (SD) | 25.41 (8.85) | 22.91 (6.93) | 24.16 (7.98) | 24.81 (8.31) | 23.19 (6.84) | 24.00 (7.59) |

Note. Columns 2–4: intention-to-treat population (all randomized participants); columns 5–7: per-protocol population (participants who completed the study). Values are n (%) or mean (SD). No statistical comparisons were made between groups (CONSORT 2025). BMI = body mass index; CONSORT = Consolidated Standards of Reporting Trials; ITT = intention-to-treat; PP = per-protocol; SD = standard deviation. □ Ketamine.

**Table 2.**
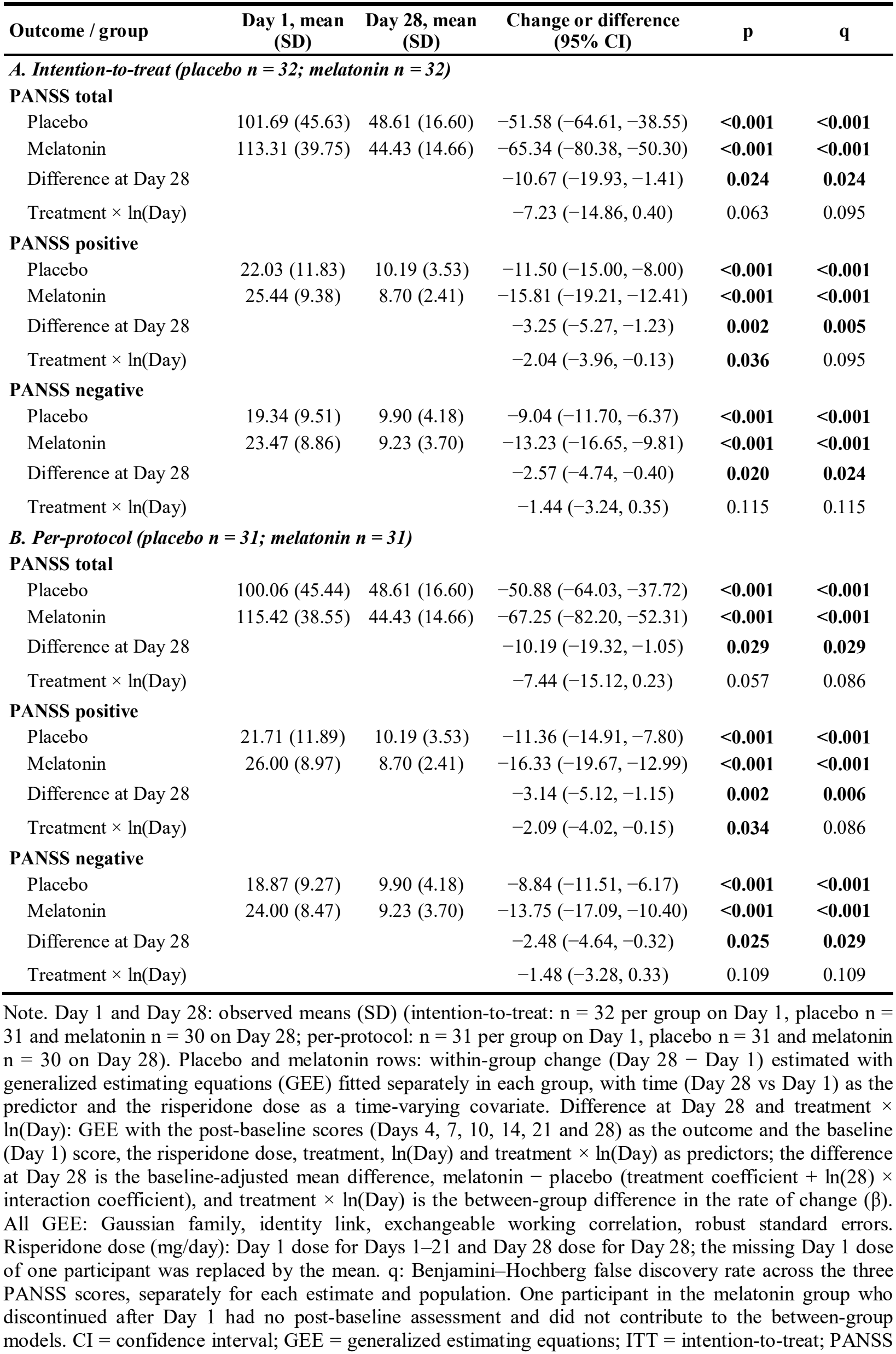
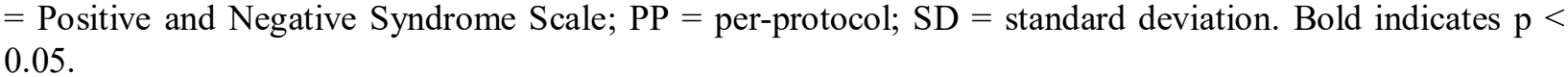
PANSS total, positive and negative scores on Day 1 and Day 28, within-group changes and between-group differences.

| **Outcome / group** | **Day 1, mean (SD)** | **Day 28, mean (SD)** | **Change or difference (95% CI)** | **p** | **q** |
|---|---|---|---|---|---|
| ***A. Intention-to-treat (placebo n = 32; melatonin n = 32)*** |  |  |  |  |  |
| **PANSS total** |  |  |  |  |  |
| Placebo | 101.69 (45.63) | 48.61 (16.60) | −51.58 (−64.61, −38.55) | **<0.001** | **<0.001** |
| Melatonin | 113.31 (39.75) | 44.43 (14.66) | −65.34 (−80.38, −50.30) | **<0.001** | **<0.001** |
| Difference at Day 28 |  |  | −10.67 (−19.93, −1.41) | **0.024** | **0.024** |
| Treatment × ln(Day) |  |  | −7.23 (−14.86, 0.40) | 0.063 | 0.095 |
| **PANSS positive** |  |  |  |  |  |
| Placebo | 22.03 (11.83) | 10.19 (3.53) | −11.50 (−15.00, −8.00) | **<0.001** | **<0.001** |
| Melatonin | 25.44 (9.38) | 8.70 (2.41) | −15.81 (−19.21, −12.41) | **<0.001** | **<0.001** |
| Difference at Day 28 |  |  | −3.25 (−5.27, −1.23) | **0.002** | **0.005** |
| Treatment × ln(Day) |  |  | −2.04 (−3.96, −0.13) | **0.036** | 0.095 |
| **PANSS negative** |  |  |  |  |  |
| Placebo | 19.34 (9.51) | 9.90 (4.18) | −9.04 (−11.70, −6.37) | **<0.001** | **<0.001** |
| Melatonin | 23.47 (8.86) | 9.23 (3.70) | −13.23 (−16.65, −9.81) | **<0.001** | **<0.001** |
| Difference at Day 28 |  |  | −2.57 (−4.74, −0.40) | **0.020** | **0.024** |
| Treatment × ln(Day) |  |  | −1.44 (−3.24, 0.35) | 0.115 | 0.115 |
| ***B. Per-protocol (placebo n = 31; melatonin n = 31)*** |  |  |  |  |  |
| **PANSS total** |  |  |  |  |  |
| Placebo | 100.06 (45.44) | 48.61 (16.60) | −50.88 (−64.03, −37.72) | **<0.001** | **<0.001** |
| Melatonin | 115.42 (38.55) | 44.43 (14.66) | −67.25 (−82.20, −52.31) | **<0.001** | **<0.001** |
| Difference at Day 28 |  |  | −10.19 (−19.32, −1.05) | **0.029** | **0.029** |
| Treatment × ln(Day) |  |  | −7.44 (−15.12, 0.23) | 0.057 | 0.086 |
| **PANSS positive** |  |  |  |  |  |
| Placebo | 21.71 (11.89) | 10.19 (3.53) | −11.36 (−14.91, −7.80) | **<0.001** | **<0.001** |
| Melatonin | 26.00 (8.97) | 8.70 (2.41) | −16.33 (−19.67, −12.99) | **<0.001** | **<0.001** |
| Difference at Day 28 |  |  | −3.14 (−5.12, −1.15) | **0.002** | **0.006** |
| Treatment × ln(Day) |  |  | −2.09 (−4.02, −0.15) | **0.034** | 0.086 |
| **PANSS negative** |  |  |  |  |  |
| Placebo | 18.87 (9.27) | 9.90 (4.18) | −8.84 (−11.51, −6.17) | **<0.001** | **<0.001** |
| Melatonin | 24.00 (8.47) | 9.23 (3.70) | −13.75 (−17.09, −10.40) | **<0.001** | **<0.001** |
| Difference at Day 28 |  |  | −2.48 (−4.64, −0.32) | **0.025** | **0.029** |
| Treatment × ln(Day) |  |  | −1.48 (−3.28, 0.33) | 0.109 | 0.109 |

Note. Day 1 and Day 28: observed means (SD) (intention-to-treat: n = 32 per group on Day 1, placebo n = 31 and melatonin n = 30 on Day 28; per-protocol: n = 31 per group on Day 1, placebo n = 31 and melatonin n = 30 on Day 28). Placebo and melatonin rows: within-group change (Day 28 − Day 1) estimated with generalized estimating equations (GEE) fitted separately in each group, with time (Day 28 vs Day 1) as the predictor and the risperidone dose as a time-varying covariate. Difference at Day 28 and treatment × ln(Day): GEE with the post-baseline scores (Days 4, 7, 10, 14, 21 and 28) as the outcome and the baseline (Day 1) score, the risperidone dose, treatment, ln(Day) and treatment × ln(Day) as predictors; the difference at Day 28 is the baseline-adjusted mean difference, melatonin − placebo (treatment coefficient + ln(28) × interaction coefficient), and treatment × ln(Day) is the between-group difference in the rate of change (β). All GEE: Gaussian family, identity link, exchangeable working correlation, robust standard errors. Risperidone dose (mg/day): Day 1 dose for Days 1–21 and Day 28 dose for Day 28; the missing Day 1 dose of one participant was replaced by the mean. q: Benjamini–Hochberg false discovery rate across the three PANSS scores, separately for each estimate and population. One participant in the melatonin group who discontinued after Day 1 had no post-baseline assessment and did not contribute to the between-group models. CI = confidence interval; GEE = generalized estimating equations; ITT = intention-to-treat; PANSS = Positive and Negative Syndrome Scale; PP = per-protocol; SD = standard deviation. Bold indicates p < 0.05.

### 3.3. Clinical improvement

#### 3.3.1. Changes of psychotic symptoms over time

In both groups, PANSS total, positive and negative scores declined markedly over the 28 days (ln(Day): all p < 0.001; Table 2 and Figure 2). After adjustment for the baseline score and the risperidone dose, scores at Day 28 were lower in the melatonin group than in the placebo group for all three PANSS scores, and all three differences remained significant after FDR correction (Table 2). The between-group differences were significant from Day 14 for the positive subscale and from Day 21 for the total and negative scores (Figure 2). The treatment × ln(Day) interaction was nominally significant for the positive subscale but did not remain significant after FDR correction, and it was not significant for the total or negative scores (Table 2). The PP results were similar (Table 2 and Figure 2). The risperidone dose was not associated with any of the three scores (all p ≥ 0.52). In the within-group models, higher risperidone doses were associated with higher scores for some scales (e.g., PANSS positive in the melatonin group, p = 0.002), consistent with dosing according to symptom severity, but adjustment for the dose changed the estimated reductions only slightly (e.g., PANSS total in the melatonin group: -69.05 without adjustment; Table 2).

**Figure 2.**
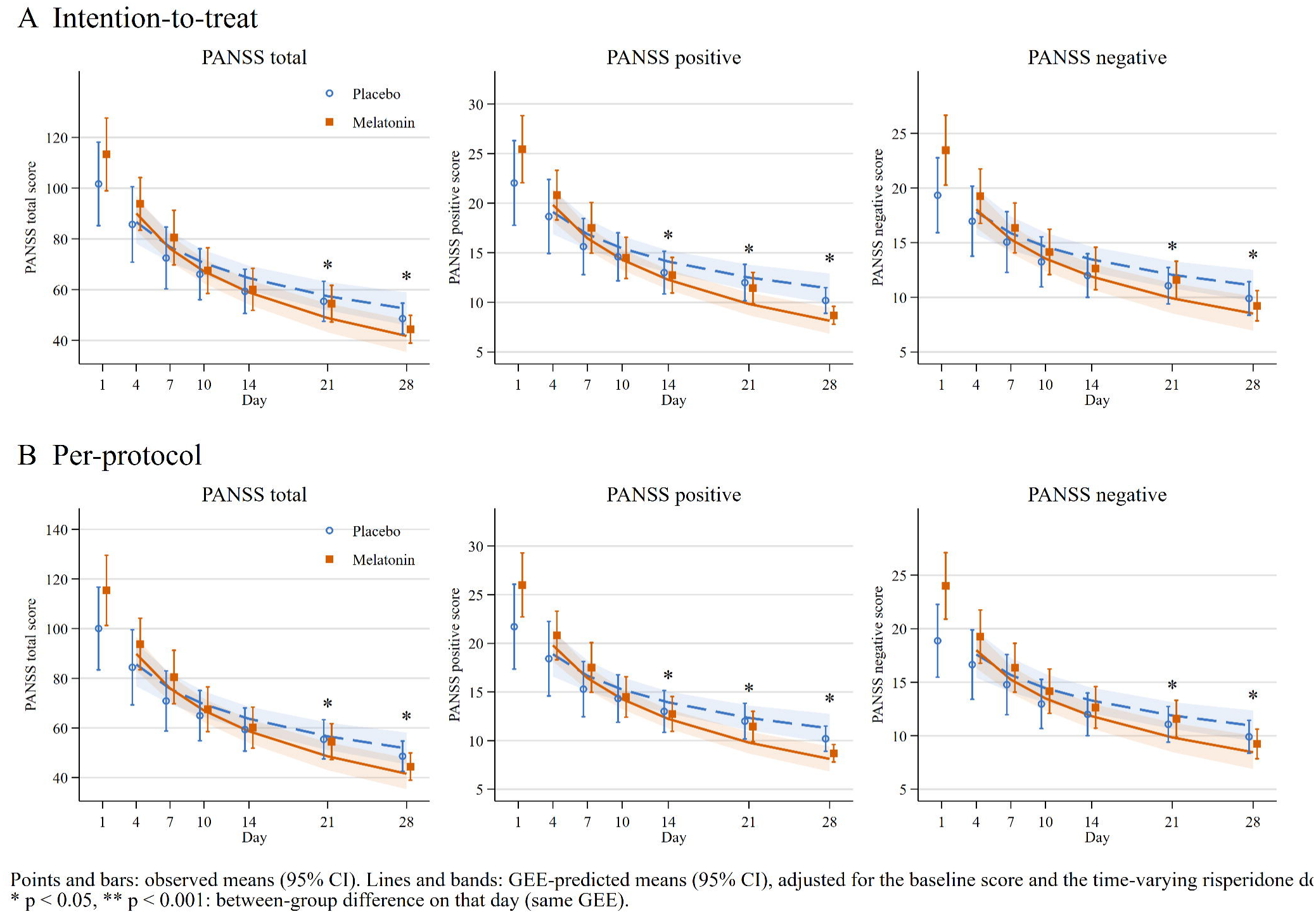
Course of PANSS total, positive and negative scores over 28 days in the melatonin and placebo groups: (A) intention-to-treat; (B) per-protocol. Note. Points and error bars show observed means (95% CI) on Days 1, 4, 7, 10, 14, 21 and 28; lines and shaded bands show means (95% CI) predicted by generalized estimating equations (Gaussian family, identity link, exchangeable working correlation, robust standard errors) with post-baseline scores as the outcome, adjusted for the baseline score and the time-varying risperidone dose and evaluated at their mean values. Predicted lines start at Day 4 because the Day 1 score entered the models as a covariate. * p < 0.05, ** p < 0.001: between-group difference (melatonin - placebo) on that day, estimated from the same model (not adjusted for multiple comparisons). ITT: placebo n = 32, melatonin n = 32 (one participant without post-baseline data did not contribute to the models); PP: n = 31 per group. CI = confidence interval; ITT = intention-to-treat; PANSS = Positive and Negative Syndrome Scale; PP = per-protocol.

#### 3.3.2. Resolution of severe paranoia

At baseline, 46 participants had severe paranoia (melatonin n = 26; placebo n = 20). By Day 28, 25 of 26 participants in the melatonin group (96.2%) and 17 of 20 in the placebo group (85.0%) had achieved sustained resolution of severe paranoia. Resolution occurred significantly earlier in the melatonin group (log-rank p = 0.008; HR 1.99, [1.03, 3.84], p = 0.041, adjusted for the baseline PWQ score and the risperidone dose; Figure 3A and ESF, Table S1). The risperidone dose was not associated with the time to resolution (p ≥ 0.60). The PP results were similar (log-rank p = 0.005; HR 2.13, [1.09, 4.18], p = 0.027; Figure 3B and ESF, Table S1).

**Figure 3.**
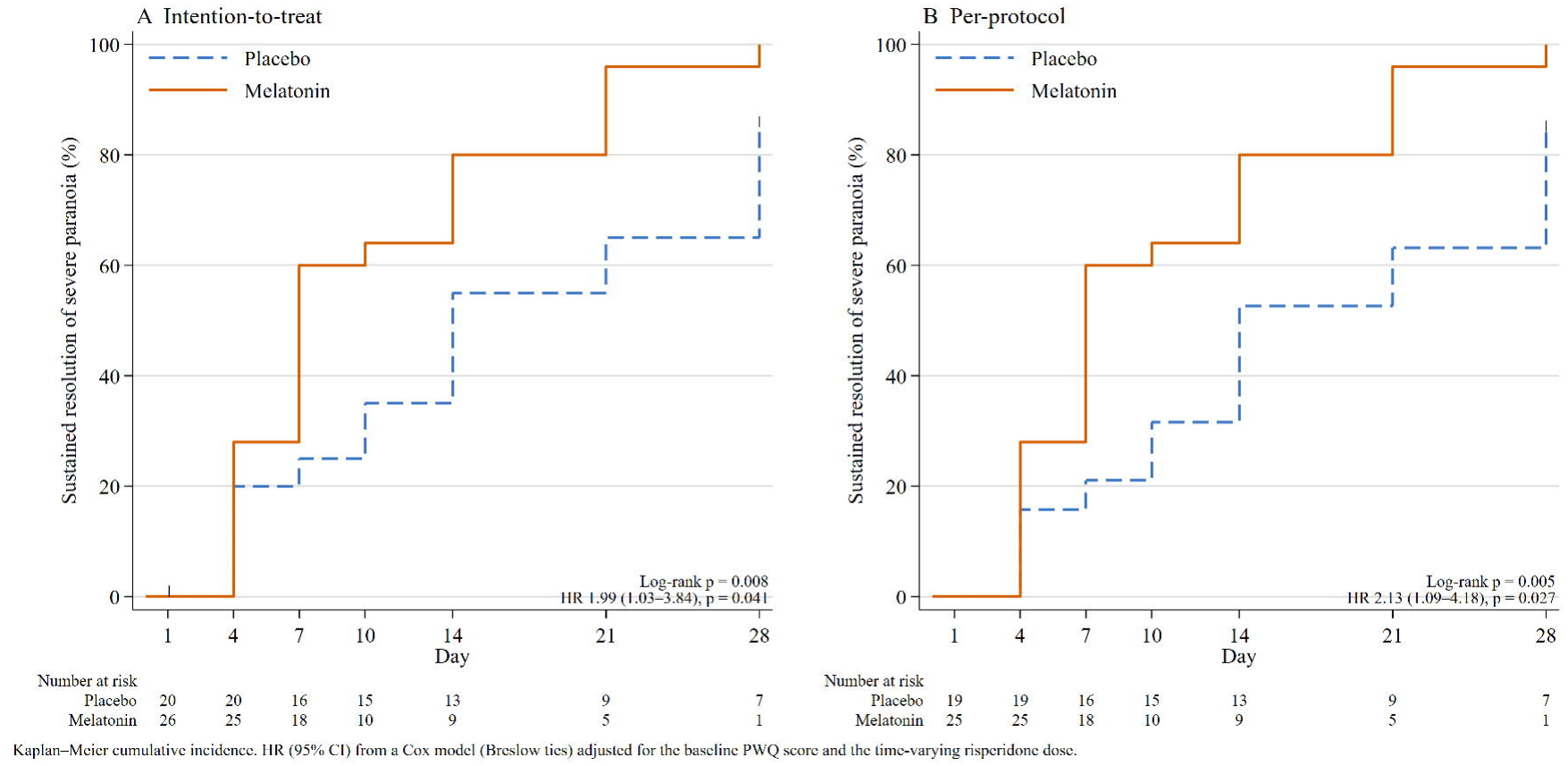
Kaplan–Meier curves for sustained resolution of severe paranoia in the melatonin and placebo groups: (A) intention-to-treat; (B) per-protocol. Note. Participants with severe paranoia (PWQ ≥ 5) at baseline (ITT: placebo n = 20, melatonin n = 26; PP: placebo n = 19, melatonin n = 25). Sustained resolution of severe paranoia: PWQ score below 5 at an assessment and at all subsequent assessments. Curves show Kaplan–Meier cumulative incidence; numbers at risk are shown below each panel. Participants without the event by Day 28 or who withdrew were censored at their last assessment. Each panel shows the log-rank p-value and the hazard ratio (HR, melatonin vs placebo; 95% CI) from a Cox model (Breslow method for ties) adjusted for the baseline PWQ score and the time-varying risperidone dose; HR > 1 indicates a faster event in the melatonin group. HR = hazard ratio; ITT = intention-to-treat; PP = per-protocol; PWQ = Paranoia Worries Questionnaire.

### 3.4. Metabolomic analysis

#### 3.4.1. Metabolite selection

In the melatonin group, supervised classification of pre- versus post-treatment plasma samples using all annotated metabolites showed good discrimination (multilevel sparse PLS-DA: cross-validated AUC = 0.919, accuracy = 0.876; multilevel OPLS-DA: R²Y = 0.87, Q² = 0.805; standard OPLS-DA permutation test p = 0.002 for R²Y and p < 0.002 for Q²; Figures 4 and 5).

**Figure 4.**
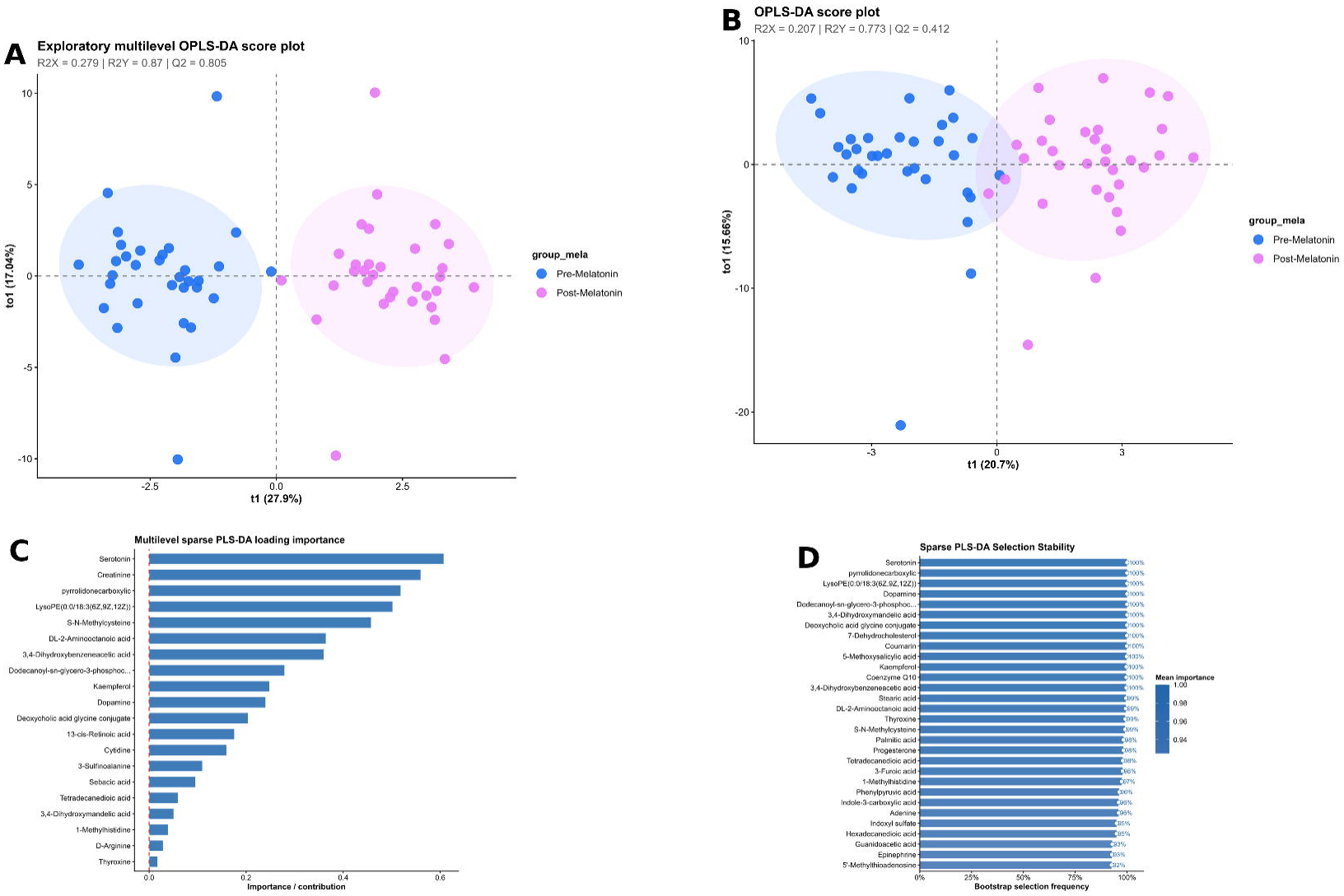
Discrimination of pre- versus post-melatonin plasma samples using all annotated metabolites: OPLS-DA score plots and sparse PLS-DA variable importance. Note. (A) Exploratory multilevel OPLS-DA and (B) standard OPLS-DA score plots; blue: pre-melatonin (Day 1); pink: post-melatonin (Day 28); ellipses indicate group distributions. (C) Loading importance of the 20 metabolites retained by the multilevel sPLS-DA. (D) Selection stability of the sPLS-DA, shown as the proportion of bootstrap samples in which each metabolite was selected (top 30 metabolites). Only samples of the melatonin group are included. OPLS-DA = orthogonal partial least squares discriminant analysis; PLS-DA = partial least squares discriminant analysis; sPLS-DA = sparse PLS-DA.

**Figure 5.**
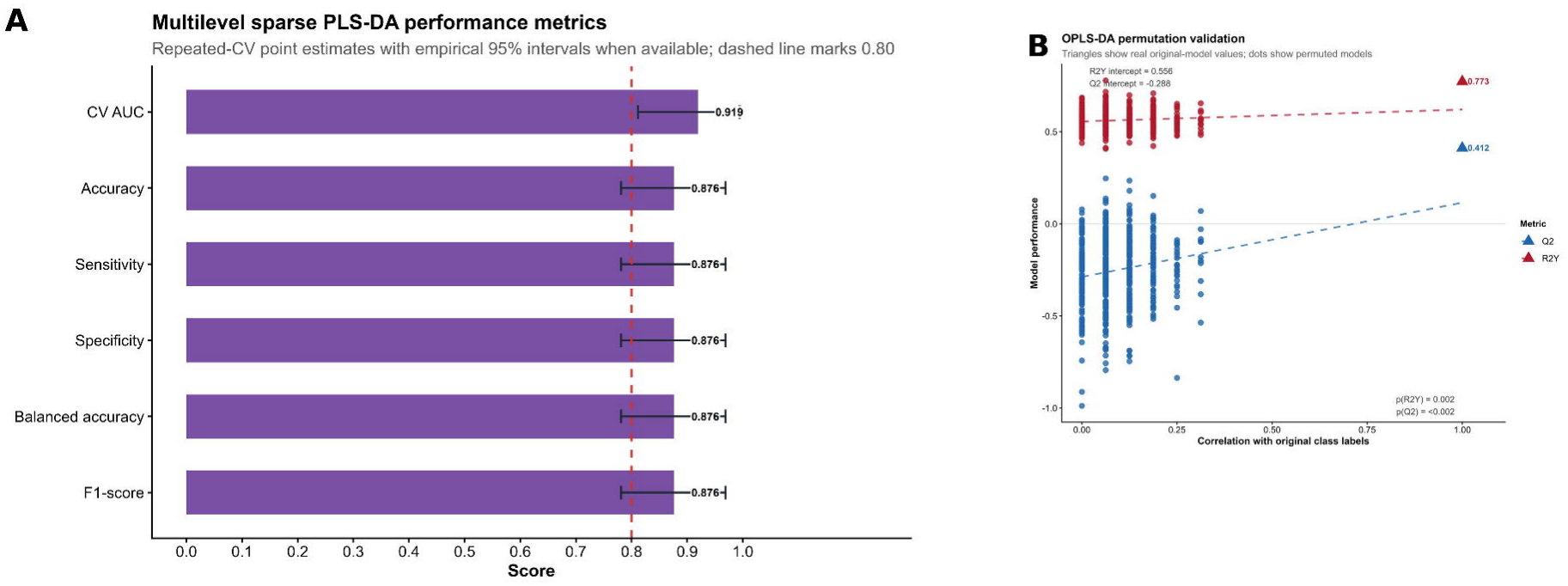
Performance of the multilevel sparse PLS-DA and permutation validation of the standard OPLS-DA using all annotated metabolites. Note. (A) Performance of the multilevel sPLS-DA: bars show point estimates from repeated cross-validation, whiskers show empirical 95% intervals, and the dashed line marks 0.80. (B) Permutation validation of the standard OPLS-DA (Figure 4B): triangles show the R²Y and Q² of the original model and dots those of models with permuted class labels; dashed lines are the regression lines used to derive the intercepts. AUC = area under the receiver operating characteristic curve; CV = cross-validation; OPLS-DA = orthogonal partial least squares discriminant analysis; PLS-DA = partial least squares discriminant analysis; sPLS-DA = sparse PLS-DA; Q² = cross-validated predictive ability; R²Y = explained variation in class membership.

Multilevel models, which account for the paired design, outperformed their standard counterparts (correct classification 86–91% versus 71–77%), and the multilevel sparse PLS-DA had the lowest Brier score (0.116 vs 0.153–0.204 for the other models). Twelve metabolites met the selection criteria; the metabolites selected by the FDR-adjusted Wilcoxon signed-rank test and effect size are displayed in the Electronic Supplementary File (ESF), Figure S1. A multilevel sparse PLS-DA restricted to these metabolites discriminated pre- from post-treatment samples with a cross-validated AUC of 0.908 and an accuracy of 0.843 (subject-aware permutation p = 0.002; Figure 6).

**Figure 6.**
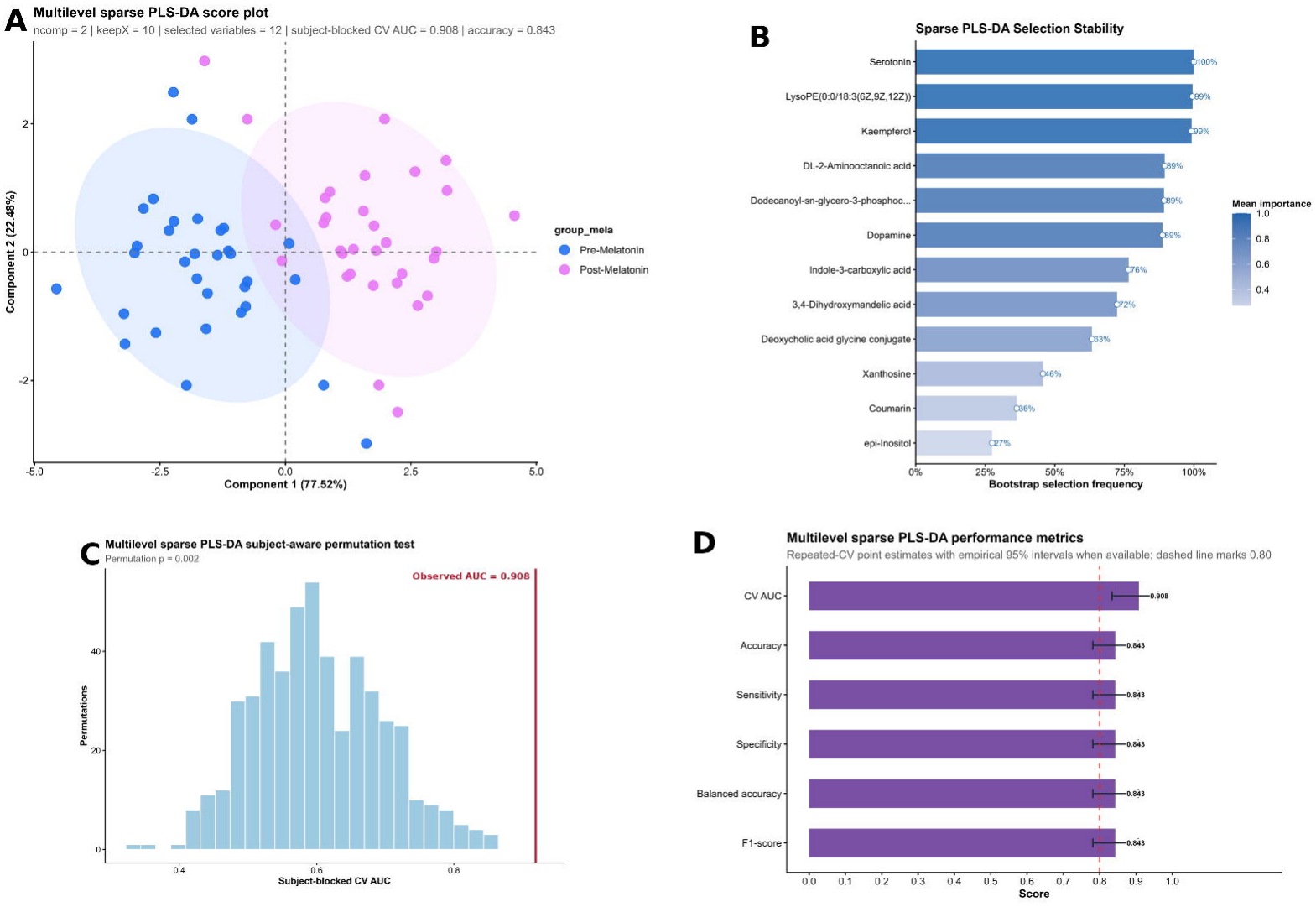
Multilevel sparse PLS-DA using the 12 selected metabolites. Note. (A) Score plot (two components; up to 10 metabolites per component); blue: pre-melatonin (Day 1); pink: post-melatonin (Day 28); ellipses indicate group distributions. (B) Selection stability, shown as the proportion of bootstrap samples in which each metabolite was selected. (C) Subject-aware permutation test: the histogram shows the cross-validated AUC of 500 models with class labels permuted within participants, and the red line the observed AUC (permutation p = 0.002). (D) Performance: bars show point estimates from repeated cross-validation, whiskers show empirical 95% intervals, and the dashed line marks 0.80. AUC = area under the receiver operating characteristic curve; CV = cross-validation; PLS-DA = partial least squares discriminant analysis; sPLS-DA = sparse PLS-DA.

After treatment, in most participants, dopamine, LPC(12:0), LysoPE(0:0/18:3), 2-aminooctanoic acid, indole-3-carboxylic acid, epi-inositol, and deoxycholic acid glycine conjugate (DCA-glycine) increased, whereas serotonin, 3,4-DHMA, and xanthosine decreased (ESF, Figure S2). Kaempferol and coumarin, which are exogenous compounds, were not considered further.

#### 3.4.2. Pre–post changes in the selected metabolites in the melatonin group

In the melatonin group, serotonin, xanthosine and 3,4-DHMA decreased from Day 1 to Day 28, whereas LPC(12:0), LysoPE(0:0/18:3), epi-inositol and DCA-glycine increased, and all of these changes remained significant after FDR correction (Table 3). Dopamine increased nominally, but not after FDR correction. The mean increases in indole-3-carboxylic acid and 2-aminooctanoic acid were not significant in the GEE models, although most participants showed an increase (71% and 81%, respectively) and a few participants had large changes in the opposite direction. With the Wilcoxon signed-rank test, which was used for selection, all ten metabolites changed significantly, also after FDR correction (Table 3). Among the modules, module 2 (dopamine + serotonin) decreased and module 3 (LPC(12:0) + LysoPE(0:0/18:3)) increased, whereas module 1 (dopamine + 3,4-DHMA) did not change. The risperidone dose was not associated with any metabolite or module (all p ≥ 0.119), and the estimates were similar without this adjustment.

**Table 3.** Plasma levels of the selected metabolites and modules on Day 1 and Day 28 and within-group changes in the melatonin group.

| **Metabolite / module** | **Day 1, mean (SD)** | **Day 28, mean (SD)** | **GEE** |  |  | **Wilcoxon signed-rank** |  |
|  |  |  | **Change (95% CI)** | **p** | **q** | **p** | **q** |
|---|---|---|---|---|---|---|---|
| Serotonin | 0.00 (1.00) | −2.73 (0.72) | −2.71 (−3.15, −2.27) | **<0.001** | **<0.001** | **<0.001** | **<0.001** |
| Xanthosine | 0.00 (1.00) | −1.42 (0.89) | −1.39 (−1.75, −1.02) | **<0.001** | **<0.001** | **<0.001** | **<0.001** |
| 3,4-DHMA | 0.00 (1.00) | −0.86 (0.46) | −0.79 (−1.15, −0.43) | **<0.001** | **<0.001** | **<0.001** | **<0.001** |
| LPC(12:0) | 0.00 (1.00) | 1.05 (1.13) | 1.06 (0.59, 1.54) | **<0.001** | **<0.001** | **<0.001** | **<0.001** |
| LysoPE(0:0/18:3) | 0.00 (1.00) | 0.88 (0.99) | 0.95 (0.46, 1.44) | **<0.001** | **<0.001** | **<0.001** | **<0.001** |
| DCA-glycine | 0.00 (1.00) | 0.69 (1.13) | 0.72 (0.18, 1.26) | **0.008** | **0.012** | **0.002** | **0.003** |
| epi-Inositol | 0.00 (1.00) | 0.81 (0.71) | 0.85 (0.36, 1.33) | **<0.001** | **0.001** | **<0.001** | **<0.001** |
| Dopamine | 0.00 (1.00) | 0.50 (1.06) | 0.50 (0.01, 0.99) | **0.047** | 0.062 | **0.004** | **0.004** |
| Indole-3-carboxylic acid | 0.00 (1.00) | 0.33 (1.54) | 0.39 (−0.20, 0.98) | 0.198 | 0.214 | **0.017** | **0.018** |
| 2-Aminooctanoic acid | 0.00 (1.00) | 0.38 (1.20) | 0.39 (−0.11, 0.90) | 0.126 | 0.149 | **<0.001** | **<0.001** |
| Module 1 (dopamine + 3,4-DHMA) | 0.00 (1.62) | −0.35 (1.32) | −0.29 (−1.01, 0.43) | 0.425 | 0.425 | 0.281 | 0.281 |
| Module 2 (dopamine + serotonin) | 0.00 (1.48) | −2.22 (1.37) | −2.24 (−2.93, −1.55) | **<0.001** | **<0.001** | **<0.001** | **<0.001** |
| Module 3 (LPC(12:0) + LysoPE(0:0/18:3)) | 0.00 (1.89) | 1.93 (2.02) | 2.02 (1.06, 2.97) | **<0.001** | **<0.001** | **<0.001** | **<0.001** |

Note. Melatonin group, n = 31 (identical in the intention-to-treat and per-protocol populations, because the two participants who discontinued had no Day 28 samples). Metabolite levels are log10-transformed peak intensities expressed as z-scores relative to the melatonin group at Day 1; module scores are sums of these z-scores. Values on Day 1 and Day 28 are means (SD). Change: Day 28 − Day 1, estimated with generalized estimating equations (GEE; Gaussian family, identity link, exchangeable working correlation, robust standard errors) with time (Day 28 vs Day 1) as the predictor and the risperidone dose (mg/day on Day 1 and Day 28) as a time-varying covariate; models for the modules were additionally adjusted for BMI. Wilcoxon signed-rank test of the paired Day 1 and Day 28 values, the test used for metabolite selection. q: Benjamini–Hochberg false discovery rate across the 13 metabolites and modules, separately for each test. Because the metabolites were selected on the basis of their pre–post change in the melatonin group, these tests are descriptive. 3,4-DHMA = 3,4-dihydroxymandelic acid; BMI = body mass index; CI = confidence interval; DCA-glycine = deoxycholic acid glycine conjugate (glycodeoxycholic acid); GEE = generalized estimating equations; LPC = lysophosphatidylcholine; LysoPE = lysophosphatidylethanolamine; SD = standard deviation. Bold indicates p < 0.05.

#### 3.4.3. Relationship between changes in metabolites and clinical improvement

In the melatonin group, greater reductions in PANSS positive scores were nominally associated with greater decreases in xanthosine and with greater increases in LPC(12:0) in both the Spearman correlation and the linear regression analyses (Table 4). These associations did not remain significant after FDR correction.

**Table 4.** Associations between changes in metabolites and modules and the change in PANSS positive score in the melatonin group.

| **Metabolite / module** | **Spearman correlation** |  |  | **Linear regression** |  |  |
|  | **ρ** | **p** | **q** | **β** | **p** | **q** |
|---|---|---|---|---|---|---|
| Serotonin | 0.237 | 0.206 | 0.480 | 1.88 | 0.129 | 0.210 |
| Xanthosine | 0.478 | **0.008** | 0.103 | 4.20 | **0.006** | 0.060 |
| LPC(12:0) | −0.439 | **0.016** | 0.103 | −2.93 | **0.009** | 0.060 |
| Dopamine | −0.071 | 0.708 | 0.708 | −1.03 | 0.321 | 0.379 |
| LysoPE(0:0/18:3) | −0.169 | 0.369 | 0.511 | −2.19 | **0.045** | 0.118 |
| DCA-glycine | −0.181 | 0.335 | 0.511 | −2.11 | **0.029** | 0.094 |
| 3,4-DHMA | 0.324 | 0.081 | 0.266 | 1.91 | 0.213 | 0.277 |
| Indole-3-carboxylic acid | 0.114 | 0.545 | 0.626 | −1.12 | 0.213 | 0.277 |
| epi-Inositol | −0.105 | 0.577 | 0.626 | −2.08 | 0.057 | 0.123 |
| 2-Aminooctanoic acid | −0.212 | 0.258 | 0.480 | −1.74 | 0.084 | 0.156 |
| Module 1 (dopamine + 3,4-DHMA) | 0.227 | 0.227 | 0.480 | −0.09 | 0.907 | 0.907 |
| Module 2 (dopamine + serotonin) | 0.161 | 0.393 | 0.511 | 0.15 | 0.853 | 0.907 |
| Module 3 (LPC(12:0) + LysoPE(0:0/18:3)) | −0.323 | 0.082 | 0.266 | −1.44 | **0.014** | 0.060 |

Note. Melatonin group, n = 30 (participants with Day 1 and Day 28 values of both the metabolites and the PANSS; identical in the intention-to-treat and per-protocol populations). Changes were calculated as Day 28 minus Day 1 values; metabolite levels are log10-transformed peak intensities expressed as z-scores relative to the melatonin group at Day 1, and module scores are sums of these z-scores. ρ: Spearman rank correlation; β: unstandardized coefficient of the linear regression of the change in PANSS positive score on the change in the metabolite or module. q: Benjamini–Hochberg false discovery rate across the 13 metabolites and modules for each method. Exploratory analysis. Additional adjustment for the change in risperidone dose did not materially change the β estimates, and the change in risperidone dose was not associated with the change in PANSS positive score (all p ≥ 0.28). 3,4-DHMA = 3,4-dihydroxymandelic acid; DCA-glycine = deoxycholic acid glycine conjugate (glycodeoxycholic acid); LPC = lysophosphatidylcholine; LysoPE = lysophosphatidylethanolamine; PANSS = Positive and Negative Syndrome Scale. Bold indicates p < 0.05.

In linear regression only, increases in LysoPE(0:0/18:3), DCA-glycine and module 3 (LPC(12:0) + LysoPE(0:0/18:3)) were also nominally associated with greater reductions in PANSS positive scores, whereas changes in serotonin and dopamine were not associated with changes in PANSS positive scores. No association remained significant after FDR correction (Table 4). Additional adjustment for the change in risperidone dose did not materially change these estimates, and the change in risperidone dose was not associated with the change in PANSS positive scores (all p ≥ 0.28). No metabolite or module was associated with the change in PANSS negative score (all p ≥ 0.085; all q ≥ 0.46; ESF, Table S2).

### 3.5. Adverse events

No serious adverse event occurred during the trial. Adverse events were reported by 13 participants (40.6%) in the melatonin group and 17 (53.1%) in the placebo group (p = 0.453); headache (34.4% in both groups) and somnolence (28.1% vs 34.4%) were the most common, and no individual adverse event differed between groups. Extrapyramidal symptoms were observed in 8 participants (25.0%) in the melatonin group and 6 (18.8%) in the placebo group (p = 0.763), most commonly tremor (ESF, Table S3).

## 4. DISCUSSION

To our knowledge, this is the first trial examining the effects of melatonin in MAP patients. Our findings suggest that adjunctive melatonin may improve psychotic symptoms and accelerate the resolution of severe paranoia in patients with MAP.

After 28 days of adding 10 mg of melatonin to the standard treatment, the melatonin group showed greater improvement in psychotic symptoms than the placebo group. After adjustment for baseline scores and risperidone dose, PANSS total, positive and negative scores at Day 28 were lower in the melatonin group, and all three differences remained significant after FDR correction. Because the melatonin group had higher PANSS scores at baseline, baseline adjustment was essential; the adjusted differences indicate that the benefit is not explained by the baseline imbalance or by regression toward the mean. The differences in the rate of decline (treatment × ln(Day)) were smaller and did not survive FDR correction, so the evidence is strongest for lower symptom levels at the end of treatment; the effect on negative symptoms should be interpreted with caution. The improvement of psychotic symptoms was also confirmed with a significant result of survival analysis, showing that the melatonin group achieved faster sustained resolution of severe paranoia. MAP was identified as a condition whose etiology is a combination of many pathways, including neurotransmitter dysregulation, neural inflammation, oxidative stress and so on (Al-Hakeim et al., 2022, 2023; Hsieh et al., 2014; Kalayasiri et al., 2023). These mechanisms interact together to contribute to the development of psychotic symptoms (Edinof et al., 2022; Hsieh et al., 2014; Lwin et al., 2021). Melatonin has well-documented anti-inflammatory and antioxidant properties and protects against MA-induced neurotoxicity in preclinical studies (Ghorbani et al., 2025; Imam et al., 2026; Jumnongprakhon et al., 2014, 2015, 2016b, 2016a, 2017; Komlao et al., 2023; Lwin et al., 2021), which may contribute to the symptom improvement observed in this trial. Because positive symptoms, especially paranoia, are primary symptoms of MAP, this clinical improvement is meaningful in MAP management.

To explore possible biological correlates of this improvement, we examined the changes in plasma metabolites from before to after treatment in the melatonin group and their associations with the improvement in positive and negative symptoms.

Adjunctive melatonin treatment was accompanied by a distinct shift in the plasma metabolome. Supervised models clearly separated pre- from post-treatment samples in the melatonin group, and a small set of metabolites from monoamine, purine, lysophospholipid, bile acid and inositol metabolism changed consistently within participants: serotonin, xanthosine and 3,4-DHMA decreased, whereas LPC(12:0), LysoPE(0:0/18:3), DCA-glycine and epi-inositol increased, and these changes were not explained by the risperidone dose. Serotonin, the biosynthetic precursor of melatonin, showed the largest decrease. Because most circulating serotonin is synthesized in the gut and stored in platelets, this decrease more likely reflects changes in peripheral tryptophan–serotonin metabolism than in central serotonergic activity. These pre–post changes describe the metabolic profile that accompanied clinical improvement during melatonin treatment, to which recovery-related factors, such as abstinence from MA, hospitalization with a controlled diet and sleep schedule, and standard treatment, may also contribute. The associations described below should therefore be interpreted as correlates of clinical improvement during treatment, and because none of them remained significant after FDR correction, they are hypothesis-generating.

First, xanthosine decreased markedly during melatonin treatment and was the only decreasing metabolite associated with improvement: greater decreases in xanthosine accompanied greater reductions in PANSS positive scores. This finding supports a link between psychosis and purine metabolism. By causing mitochondrial stress, MA increases flux through purine catabolism, supplying substrates for xanthine oxidase and thereby increasing reactive oxygen species production and oxidative stress (Battelli et al., 2016; Cadet et al., 2007; Shrestha et al., 2022; X. Yang et al., 2018). Moreover, purine metabolism is directly related to psychosis. According to the adenosine hypothesis of SCZ, reduced adenosinergic tone, which normally restrains dopamine transmission, contributes to dopaminergic hyperactivity and positive symptoms (Boison et al., 2012; Ferré et al., 1997; Lara & Souza, 2000; Singer & Yee, 2023).

In addition, altered purine metabolites, including xanthine and uric acid, have been reported in patients with psychosis and in relation to treatment response (Furuhashi, 2020; Lara & Souza, 2000; Yao et al., 2010, 2012). Because xanthosine lies downstream of adenosine, however, these interpretations remain speculative.

Dopamine increased after treatment in most participants of the melatonin group. Given the central role of dopaminergic dysregulation in MAP, this finding requires careful interpretation. Plasma dopamine does not measure central dopaminergic neurotransmission: dopamine does not cross the blood–brain barrier, and circulating dopamine derives largely from peripheral sources, in particular the gastrointestinal tract and mesenteric organs and sympathetic nerves, and circulates mainly in sulfoconjugated form (Eisenhofer et al., 1997; Goldstein & Holmes, 2008). An increase in plasma dopamine therefore cannot be interpreted as an increase in central dopaminergic activity, nor automatically as beneficial or harmful. In the present trial, the increase in dopamine was small, did not remain significant after FDR correction and was not associated with the change in positive symptoms, suggesting that it reflects peripheral metabolic changes during abstinence and treatment, such as changes in diet and gut catecholamine production, rather than an effect of melatonin on central dopamine pathways.

Second, our findings suggest a role of membrane lipid metabolism in MAP. Both lysophospholipids and their module increased significantly during melatonin treatment, and a greater increase in LPC(12:0), LysoPE(0:0/18:3), and their module was associated with greater improvement of positive symptoms. The coordinated increases in LPC(12:0) and LysoPE(0:0/18:3), together with their associations with improvement in positive psychotic symptoms, suggest that glycerophospholipid remodeling may be involved in the metabolic response observed during adjunctive melatonin treatment. These findings are compatible with adaptive membrane lipid remodeling, although increased lysophospholipid concentrations do not independently establish membrane repair or protection against oxidative damage.

MA causes lipid peroxidation and oxidative damage to neuronal membranes (Afzali et al., 2022; Al-Hakeim et al., 2022, 2023), and the membrane phospholipid hypothesis of SCZ proposes that disturbed phospholipid metabolism alters membrane composition, receptor function and signal transduction (Fenton et al., 2000; Horrobin, 1998). In addition, reduced lysophosphatidylcholine and lysophosphatidylethanolamine levels have been reported in patients with first-episode psychosis and SCZ, with some changes related to symptom severity or treatment response (Liu et al., 2021; Orešič et al., 2012; D. Wang et al., 2019). The increase in lysophospholipids during treatment and its association with the improvement in positive symptoms may therefore indicate the recovery of membrane lipid homeostasis as oxidative and inflammatory stress subsides.

Third, an association with improvement in positive symptoms was observed for DCA-glycine, although only in the linear regression model. This finding may point to a role of bile acids in psychosis. Alterations in bile acids and in the gut microbiota that produces them have been reported in SCZ and in MA use disorder (Qing et al., 2022; Y. Yang et al., 2021; Zhang et al., 2022), suggesting a possible role of the gut–brain axis.

Notably, the metabolic associations were observed for positive but not negative symptoms. This is in line with the clinical presentation of MAP, which is dominated by positive symptoms, particularly persecutory delusions and auditory and visual hallucinations, whereas negative symptoms appear to be less pronounced than in SCZ, at least in its chronic course (Wearne & Cornish, 2018). Positive symptoms in MAP are closely tied to the acute neurochemical, oxidative and inflammatory effects of MA and tend to resolve within days to weeks of abstinence, and may therefore be the dimension most closely linked to the reversible metabolic changes identified here.

Indole-3-carboxylic acid also increased after treatment in most participants, although the mean change was not significant in the GEE model because a few participants showed large decreases (Table 3), and this change was not associated with symptom change. Indole-3-carboxylic acid is a product of tryptophan metabolism, to which the gut microbiota contributes substantially; microbial indole derivatives act on the aryl hydrocarbon receptor and have been implicated in intestinal barrier function, immune regulation and antioxidant defense (Roager & Licht, 2018; Su et al., 2022). Because tryptophan is also the precursor of serotonin and melatonin, the increase in indole-3-carboxylic acid may indicate a shift in tryptophan metabolism toward the indole pathway during recovery, possibly related to changes in diet and gut microbiota after admission. Together with the findings for DCA-glycine, this observation points to microbiota-associated metabolic pathways as a target for future studies, but it cannot be interpreted as a specific effect of melatonin.

## Limitations

This study has several limitations. First, the sample size was small, only male inpatients were enrolled, and the follow-up lasted only 28 days. The small sample limits the precision of the estimates and the power to detect modest effects, the findings may not apply to women or outpatients with MAP, and whether the improvements persist after discharge remains unknown. Secondly, medications given for antipsychotic side effects (trihexyphenidyl, beta-blockers and benzodiazepines) were not recorded. These drugs could not be accounted for in the analyses and may have influenced both the clinical outcomes and the plasma metabolite levels. Finally, metabolites were measured in peripheral blood, which may not reflect metabolic processes in the brain. Plasma metabolite levels are also affected by diet, peripheral metabolism and other systemic factors, so the observed metabolic changes should be interpreted with caution.

## 5. CONCLUSION

Adding melatonin to standard treatment improved psychotic symptoms in patients with MAP. In the melatonin group, clinical improvement was associated with changes in plasma metabolites, particularly xanthosine and lysophospholipids, although these exploratory associations did not survive FDR correction. Larger randomized controlled trials including both sexes are warranted to confirm these findings.

## Supporting information

ESF

## Data Availability

The participants of this study did not give written consent for their data to be shared publicly, so due to the sensitive nature of the research supporting data is not available.

