## Supplementary material for "Adjunctive Melatonin in Methamphetamine-Induced Psychosis: Clinical Improvement and Associated Metabolic Changes in a Randomized Controlled Trial": ESF: MELAMETH - Psychosis Metabolites - Supplementary.docx

**Supplementary File**

**Table S1. Sustained resolution of severe paranoia among participants with severe paranoia at baseline (PWQ ≥ 5)**

*A. Kaplan–Meier cumulative incidence by treatment arm*

| **Time point** | **ITT placebo (n = 20)** | **ITT melatonin (n = 26)** | **PP placebo (n = 19)** | **PP melatonin (n = 25)** |
| --- | --- | --- | --- | --- |
| Day 4 | 20.0 (8.0, 44.9) | 28.0 (14.5, 49.9) | 15.8 (5.4, 41.3) | 28.0 (14.5, 49.9) |
| Day 7 | 25.0 (11.3, 50.0) | 60.0 (41.9, 78.7) | 21.1 (8.5, 46.8) | 60.0 (41.9, 78.7) |
| Day 10 | 35.0 (18.5, 59.7) | 64.0 (45.8, 81.8) | 31.6 (15.6, 57.2) | 64.0 (45.8, 81.8) |
| Day 14 | 55.0 (35.3, 76.9) | 80.0 (62.8, 92.7) | 52.6 (32.7, 75.6) | 80.0 (62.8, 92.7) |
| Day 21 | 65.0 (44.8, 84.3) | 96.0 (83.0, 99.7) | 63.2 (42.5, 83.5) | 96.0 (83.0, 99.7) |
| Day 28 | 85.0 (66.5, 96.3) | 100.0 | 84.2 (65.1, 96.1) | 100.0 |
| Total events, n/N (%) | 17/20 (85.0) | 25/26 (96.2) | 16/19 (84.2) | 25/25 (100.0) |

Note. Columns 2–3: intention-to-treat; columns 4–5: per-protocol. Kaplan–Meier estimates of the cumulative proportion of participants with the event, % (95% CI, log–log). Restricted to participants with PWQ ≥ 5 at Day 1. Event: PWQ < 5 sustained until the end of follow-up; time in days from Day 1. Log-rank test: ITT χ²(1) = 6.94, p = 0.008; PP χ²(1) = 8.02, p = 0.005. CI = confidence interval; ITT = intention-to-treat; PP = per-protocol; PWQ = Paranoia Worries Questionnaire.

*B. Cox proportional hazards model*

| **Variable** | **Intention-to-treat** | | **Per-protocol** | |
| --- | --- | --- | --- | --- |
|  | **HR (95% CI)** | **p** | **HR (95% CI)** | **p** |
| Melatonin vs placebo | **1.99 (1.03, 3.84)** | **0.041** | **2.13 (1.09, 4.18)** | **0.027** |
| Baseline PWQ score (per point) | 0.895 (0.806, 0.993) | **0.037** | 0.896 (0.806, 0.997) | **0.043** |
| Risperidone dose (per mg/day) | 1.08 (0.81, 1.44) | 0.604 | 1.06 (0.79, 1.42) | 0.690 |

Note. Cox regression with the Breslow method for ties, adjusted for the baseline PWQ score and the risperidone dose. ITT: n = 46, 42 events, 600 person-days; PP: n = 44, 41 events, 595 person-days. Risperidone dose (mg/day): time-varying covariate, as in the GEE models (Day 1 dose up to Day 21 and Day 28 dose thereafter; the missing Day 1 dose of one participant was replaced by the mean). Proportional hazards assumption (Schoenfeld residuals for treatment): ITT p = 0.705; PP p = 0.880. HR > 1 indicates a higher rate of the event with melatonin. CI = confidence interval; GEE = generalized estimating equations; HR = hazard ratio; ITT = intention-to-treat; PP = per-protocol; PWQ = Paranoia Worries Questionnaire. Bold indicates p < 0.05.

**Table S2. Associations between changes in metabolites and modules and the change in PANSS negative score in the melatonin group**

| **Metabolite / module** | **Spearman correlation** | | | **Linear regression** | | |
| --- | --- | --- | --- | --- | --- | --- |
|  | **ρ** | **p** | **q** | **β** | **p** | **q** |
| Serotonin | 0.255 | 0.174 | 0.460 | 2.03 | 0.085 | 0.486 |
| Xanthosine | 0.274 | 0.142 | 0.460 | 1.97 | 0.200 | 0.486 |
| LPC(12:0) | −0.306 | 0.100 | 0.460 | −1.54 | 0.171 | 0.486 |
| Dopamine | 0.033 | 0.861 | 0.929 | 0.14 | 0.887 | 0.887 |
| LysoPE(0:0/18:3) | −0.119 | 0.528 | 0.687 | −1.15 | 0.283 | 0.486 |
| DCA-glycine | −0.136 | 0.471 | 0.680 | −0.92 | 0.337 | 0.486 |
| 3,4-DHMA | 0.213 | 0.256 | 0.476 | 2.26 | 0.119 | 0.486 |
| Indole-3-carboxylic acid | 0.102 | 0.589 | 0.696 | −0.57 | 0.512 | 0.605 |
| epi-Inositol | −0.017 | 0.929 | 0.929 | −1.06 | 0.320 | 0.486 |
| 2-Aminooctanoic acid | −0.287 | 0.124 | 0.460 | −0.34 | 0.733 | 0.794 |
| Module 1 (dopamine + 3,4-DHMA) | 0.137 | 0.467 | 0.680 | 0.66 | 0.376 | 0.489 |
| Module 2 (dopamine + serotonin) | 0.234 | 0.212 | 0.460 | 0.88 | 0.240 | 0.486 |
| Module 3 (LPC(12:0) + LysoPE(0:0/18:3)) | −0.243 | 0.195 | 0.460 | −0.76 | 0.193 | 0.486 |

Note. Melatonin group, n = 30 (participants with Day 1 and Day 28 values of both the metabolites and the PANSS; identical in the intention-to-treat and per-protocol populations). Changes were calculated as Day 28 minus Day 1 values; metabolite levels are log10-transformed peak intensities expressed as z-scores relative to the melatonin group at Day 1, and module scores are sums of these z-scores. ρ: Spearman rank correlation; β: unstandardized coefficient of the linear regression of the change in PANSS negative score on the change in the metabolite or module. q: Benjamini–Hochberg false discovery rate across the 13 metabolites and modules for each method. Exploratory analysis. Additional adjustment for the change in risperidone dose did not materially change the β estimates, and the change in risperidone dose was not associated with the change in PANSS negative score (all p ≥ 0.70). 3,4-DHMA = 3,4-dihydroxymandelic acid; DCA-glycine = deoxycholic acid glycine conjugate (glycodeoxycholic acid); LPC = lysophosphatidylcholine; LysoPE = lysophosphatidylethanolamine; PANSS = Positive and Negative Syndrome Scale. Bold indicates p < 0.05.

**Table S3. Adverse events and extrapyramidal symptoms by treatment arm during the 28-day treatment period**

| **Event** | **ITT placebo (n = 32)** | **ITT melatonin (n = 32)** | **ITT p** | **PP placebo (n = 31)** | **PP melatonin (n = 31)** | **PP p** |
| --- | --- | --- | --- | --- | --- | --- |
| **Extrapyramidal symptoms (Mod-SAS)** |  |  |  |  |  |  |
| Gait | 0 (0.0) | 1 (3.1) | 1.000 | 0 (0.0) | 1 (3.2) | 1.000 |
| Arm dropping | 0 (0.0) | 2 (6.2) | 0.492 | 0 (0.0) | 1 (3.2) | 1.000 |
| Wrist rigidity | 1 (3.1) | 1 (3.1) | 1.000 | 1 (3.2) | 1 (3.2) | 1.000 |
| Tremor | 2 (6.2) | 6 (18.8) | 0.257 | 2 (6.5) | 6 (19.4) | 0.255 |
| Salivation | 3 (9.4) | 1 (3.1) | 0.613 | 3 (9.7) | 1 (3.2) | 0.612 |
| Any extrapyramidal symptom | 6 (18.8) | 8 (25.0) | 0.763 | 6 (19.4) | 7 (22.6) | 1.000 |
| **Adverse events** |  |  |  |  |  |  |
| Irritability | 1 (3.1) | 0 (0.0) | 1.000 | 1 (3.2) | 0 (0.0) | 1.000 |
| Nervousness | 1 (3.1) | 0 (0.0) | 1.000 | 1 (3.2) | 0 (0.0) | 1.000 |
| Insomnia | 3 (9.4) | 1 (3.1) | 0.613 | 3 (9.7) | 1 (3.2) | 0.612 |
| Abnormal dreams | 1 (3.1) | 0 (0.0) | 1.000 | 1 (3.2) | 0 (0.0) | 1.000 |
| Anxiety | 1 (3.1) | 2 (6.2) | 1.000 | 1 (3.2) | 2 (6.5) | 1.000 |
| Mood altered | 1 (3.1) | 0 (0.0) | 1.000 | 1 (3.2) | 0 (0.0) | 1.000 |
| Stress symptoms | 1 (3.1) | 0 (0.0) | 1.000 | 1 (3.2) | 0 (0.0) | 1.000 |
| Early morning awakening | 1 (3.1) | 1 (3.1) | 1.000 | 1 (3.2) | 1 (3.2) | 1.000 |
| Headache | 11 (34.4) | 11 (34.4) | 1.000 | 11 (35.5) | 11 (35.5) | 1.000 |
| Dizziness | 5 (15.6) | 3 (9.4) | 0.708 | 5 (16.1) | 3 (9.7) | 0.707 |
| Somnolence | 11 (34.4) | 9 (28.1) | 0.788 | 11 (35.5) | 9 (29.0) | 0.786 |
| Memory impairment | 0 (0.0) | 1 (3.1) | 1.000 | 0 (0.0) | 1 (3.2) | 1.000 |
| Disturbance in attention | 0 (0.0) | 3 (9.4) | 0.238 | 0 (0.0) | 3 (9.7) | 0.238 |
| Restless legs syndrome | 0 (0.0) | 1 (3.1) | 1.000 | 0 (0.0) | 1 (3.2) | 1.000 |
| Poor quality sleep | 0 (0.0) | 3 (9.4) | 0.238 | 0 (0.0) | 3 (9.7) | 0.238 |
| Any adverse event | 17 (53.1) | 13 (40.6) | 0.453 | 17 (54.8) | 13 (41.9) | 0.446 |

Note. Columns 2–4: intention-to-treat (all randomized participants, including assessments before discontinuation); columns 5–7: per-protocol. Values are number (%) of participants with the event at any assessment during follow-up. Extrapyramidal symptoms: any item of the modified Thai Simpson–Angus Scale (Mod-SAS) rated ≥ 1 (daily assessment); items never rated ≥ 1 are not shown. p-values from Fisher’s exact test. ITT = intention-to-treat; Mod-SAS = modified Thai Simpson–Angus Scale; PP = per-protocol.

**Supplementary figures**

**Figure S1. Heatmap of the metabolites selected by the FDR-adjusted Wilcoxon signed-rank test and effect size.**

Note. Columns show individual samples of the melatonin group ordered by time point (blue bar: pre-melatonin, Day 1; pink bar: post-melatonin, Day 28); colours show standardized metabolite levels (red: higher; blue: lower). Rows are ordered by hierarchical clustering. The heatmap shows the 13 metabolites that met the FDR-adjusted Wilcoxon signed-rank test (FDR < 0.05) and effect-size (|rank-biserial r| ≥ 0.30) criteria; 12 of them (all except guanidoacetic acid) met all selection criteria and were retained (Figure S2). FDR = false discovery rate; LPC = lysophosphatidylcholine; LysoPE = lysophosphatidylethanolamine.

**Figure S2. Within-subject changes in the 12 selected metabolites from pre- to post-melatonin.**

Note. Lines connect the pre-melatonin (Day 1) and post-melatonin (Day 28) values of each participant in the melatonin group; group means are shown connected by black lines. Values are pre-processed metabolite levels.
