## Supplementary figures and images for "Adjunctive Melatonin in Methamphetamine-Induced Psychosis: Clinical Improvement and Associated Metabolic Changes in a Randomized Controlled Trial"

### Figure S1.png

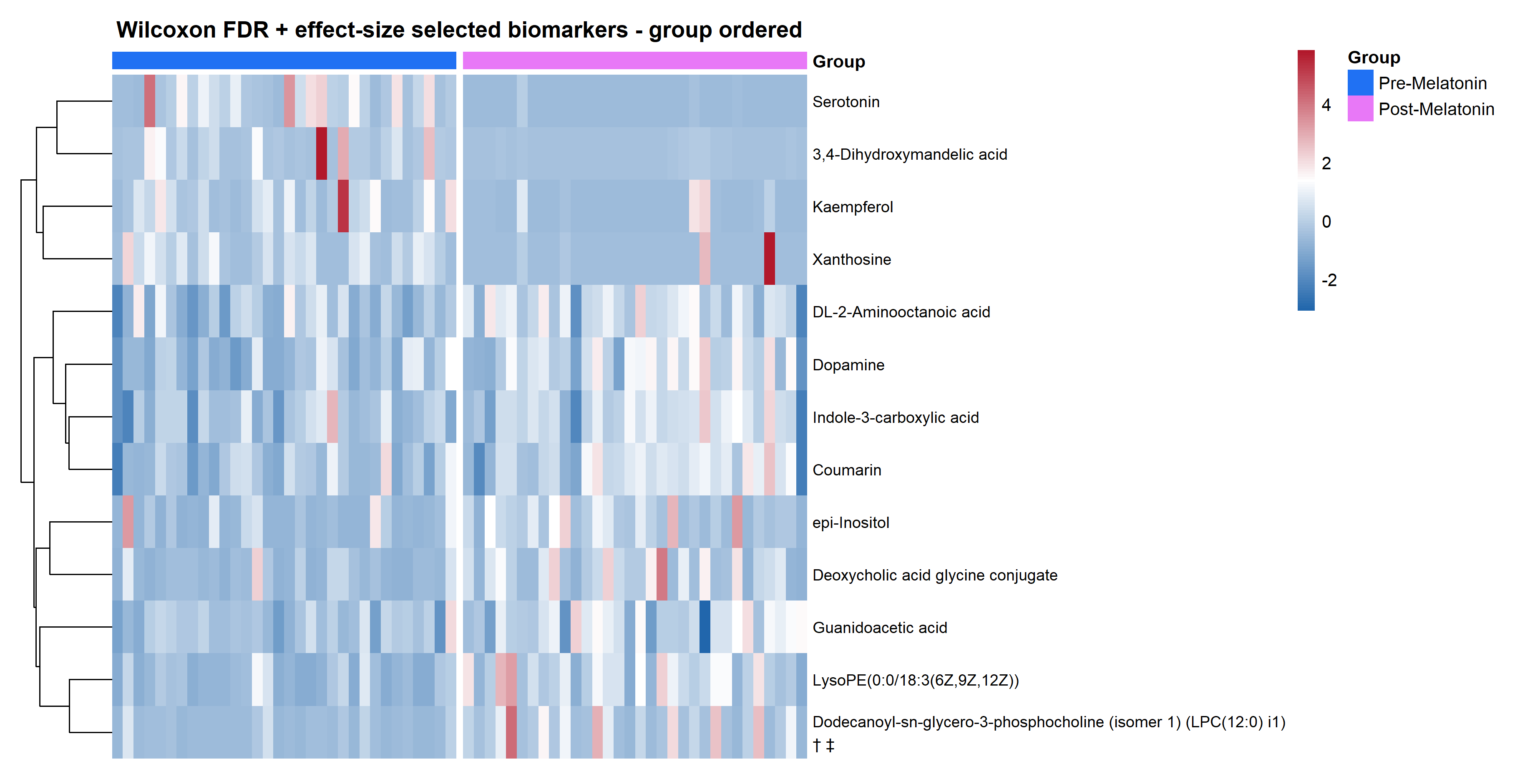

### Figure S2.png

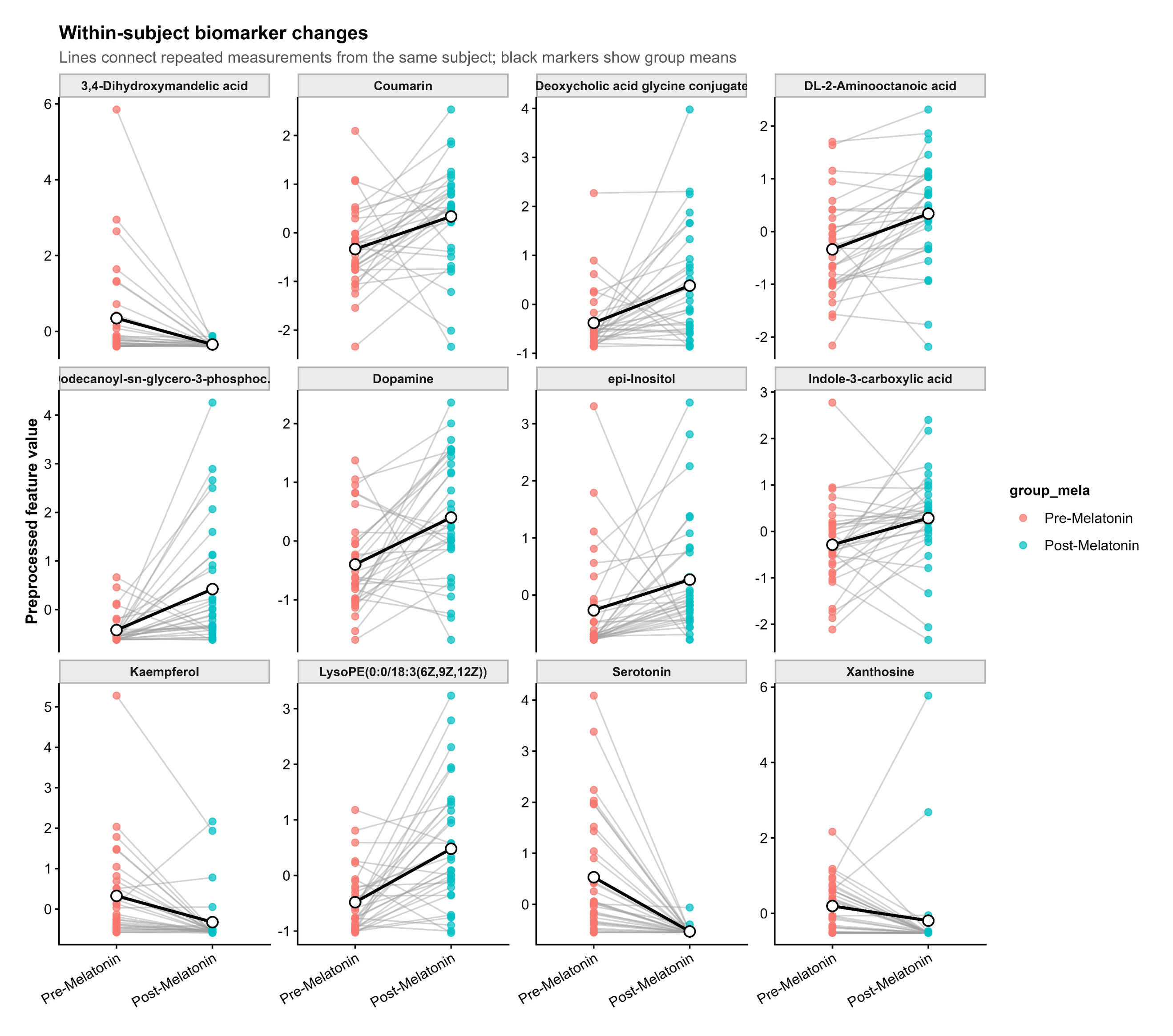
